# Development of a Target Product Profile for Paediatric Diagnostic Auditory Brainstem Response and Auditory Steady-State Response Testing Technologies - *protocol*

**DOI:** 10.64898/2026.12.15.26370529

**Authors:** Michael Messenger, Constandina Koki, Robyn Meurant, Jennifer Osborn, James Pink, Liz Messenger, Sue Mallett

## Abstract

**Background:** Approximately 1 in 1,000 babies are born with moderate to severe permanent hearing impairment, and timely diagnosis is critical for language development. In England, auditory brainstem response (ABR) testing is the principal diagnostic test following newborn hearing screening, with auditory steady-state response (ASSR) testing providing further frequency-specific information. Independent reviews have identified longstanding failings in diagnostic ABR testing, including deaf children wrongly reported as having normal hearing. The characteristics that ABR and ASSR technologies should meet in NHS services have not been defined.

**Objective:** To develop, by structured expert consensus, a Target Product Profile (TPP) for diagnostic ABR and ASSR technologies used by NHS paediatric audiology services in England to confirm or exclude hearing impairment and determine its degree and type in children.

**Methods and analysis:** A multidisciplinary TPP Development Group of at least 10 members, including representatives of organisations supporting deaf children and their families, will be established through stakeholder mapping and a publication search. Following scoping with NHS England, minimum and desirable values will be drafted across the TPP domains and agreed through up-to-three-rounds of modified Delphi (75% agreement threshold), consensus meetings and a public consultation of up to 14 days. Reporting will follow ACCORD and DELPHISTAR.

## 1. Background and rationale

Approximately 1 in 1,000 babies are born with moderate to severe permanent hearing impairment^[1, 2].^ Children identified and supported within the first six months of life can achieve spoken language comparable with that of their hearing peers, and international benchmarks recommend diagnosis by three months of age^[1-3]^. Early diagnosis is increasingly time-critical, as treatment for congenital cytomegalovirus infection must begin within four weeks of birth and gene therapies for genetic deafness are emerging^[1]^.

In England, babies who do not show a clear response on newborn hearing screening are referred to paediatric audiology services, where diagnostic auditory brainstem response (ABR) testing is the principal test used to confirm or exclude hearing impairment and to estimate hearing thresholds^[1, 4, 5]^. ABR is also used in older infants and young children who cannot complete behavioural assessment, often under sedation or general anaesthesia^[1, 6]^, and auditory steady-state response (ASSR) testing, typically delivered on the same equipment, provides additional frequency-specific information^[7]^. Testing is technically demanding: near threshold the ABR may be 0.1 µV or smaller, against background activity of 2 µV to more than 20 µV, so thousands of responses must be averaged and each recording judged against defined response criteria^[5]^.

The Kingdon review of children’s hearing services in England found that nearly 300 children had been harmed by missed or late identification of deafness^[1]^. Concerns about diagnostic ABR are longstanding: between 2008 and 2013, 13 of 113 screening programmes were referring babies to departments providing unsafe ABR testing, and more recently children reported as having normal hearing following ABR were found to be deaf^[1]^. Comparable failings have been identified in Scotland^[8, 9]^. The review described ageing equipment, inadequate test environments, variable competence, limited peer review and a lack of agreed test settings, and recommended investment in technologies, including machine learning, to support interpretation^[1]^. NHS England has since introduced a national review of historical ABR recordings, double reporting where risks are identified and defined competency requirements^[10, 11]^.

ABR and ASSR systems differ in their stimulus options, response detection, data management and support for interpretation, and automated and AI-assisted approaches are emerging, yet there is no agreed consensus on the key safety and performance characteristics they should meet. Commissioned by NHS England, this protocol describes the development of a Target Product Profile (TPP), through structured multidisciplinary consensus, defining the minimum and desirable characteristics of such technologies^[12-15]^, to inform commissioning, procurement, service improvement and evaluation, and to signal NHS requirements to developers and funders.

## 2. Aim and objectives

### Aim

To establish, through structured expert consensus, a TPP for diagnostic ABR and ASSR testing technologies used by NHS paediatric audiology services in England to confirm or exclude hearing impairment, determine its degree and distinguish conductive from sensorineural loss in children, with the primary objective of accurate and timely diagnosis of hearing impairment to reduce missed and delayed diagnoses.

Objectives, mapped to the three development phases:

1. **Scoping phase:** confirm the intended use, scope and a prioritised list of TPP characteristics, documented in a Scope Statement agreed with NHS England.
2. **Drafting phase:** define the candidate characteristics and propose minimum and desirable values for each, documenting the supporting evidence, assumptions and areas of uncertainty.
3. **Consensus-building phase:** reach consensus through an iterative Delphi process and public consultation, and publish the final TPP with its consensus results.

## 3. Scope

The scope was developed and agreed with NHS England, informed by the Kingdon review^[1]^ and current professional guidance^[4-7, 11]^.

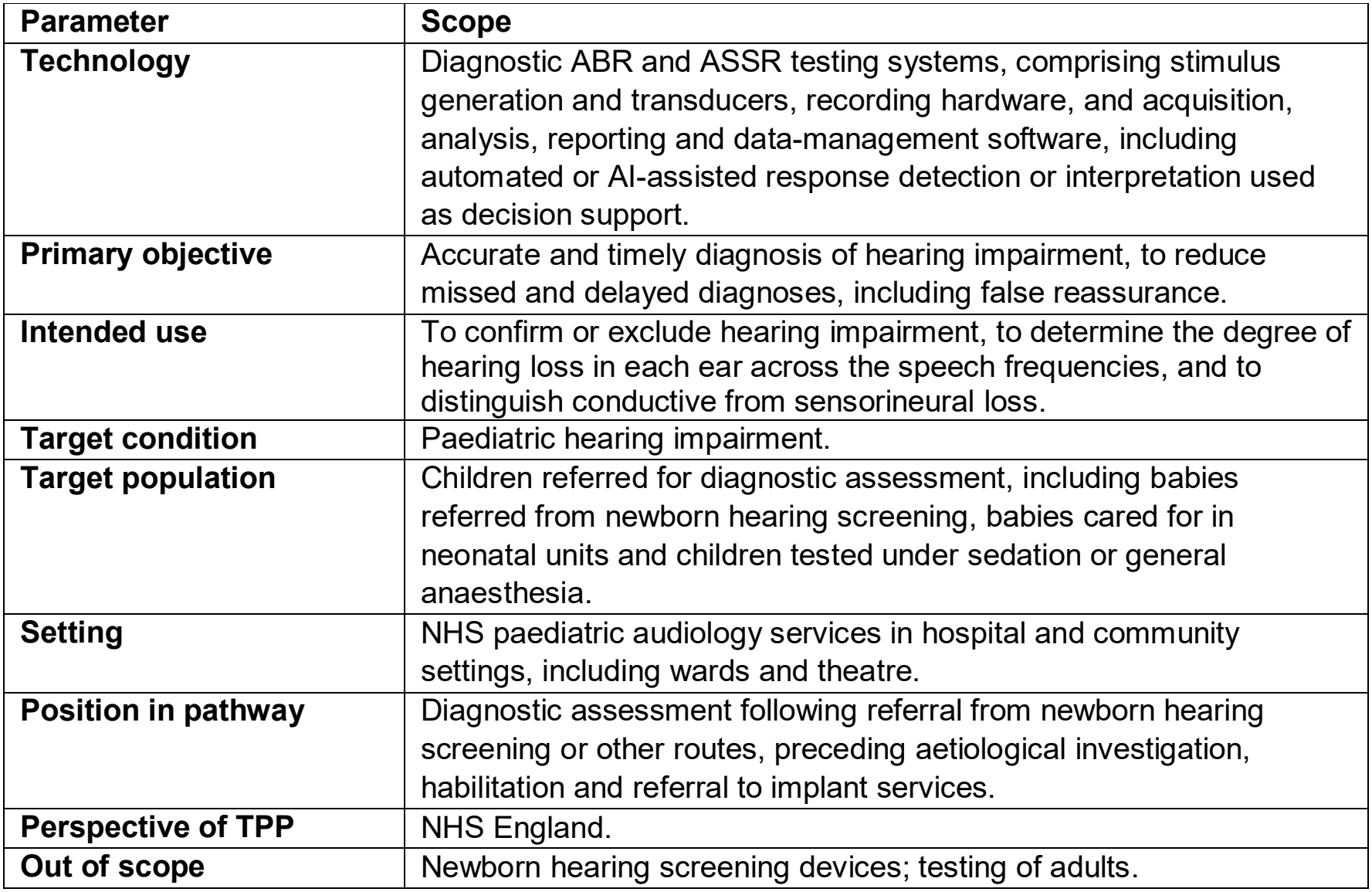

## 4. Governance and TPP Development Group

A multidisciplinary TPP Development Group of at least 10 members will be convened. The Group will be led by an NHS England Chair and facilitated by Insightful Health. A Steering Group of the Chair, facilitator and specialist advisers will support protocol development and drafting. TPP Development Group membership will aim to span the paediatric audiology pathway, including audiology and auditory electrophysiology, audiovestibular medicine, paediatrics, otolaryngology and newborn hearing screening. It will also aim to include expertise in commissioning, procurement, health technology assessment, regulation and methodology, together with representatives of organisations supporting deaf children and their families.

Members will be identified through two complementary routes: stakeholder mapping using a modified 7Ps framework^[16]^ (Table 1), supplemented through professional networks and snowball sampling; and a predefined Web of Science search for leading experts in paediatric diagnostic audiology and auditory evoked potentials, who will comprise fewer than half of the Group. Clinical members will be practicing in, or have recent experience of, NHS services in England. All members will complete a declaration of interest before participating, including interests in training, peer review, accreditation or consultancy and any relationships with technology developers, reviewed by the Chair and managed through the agreed governance process.

**Table 1.** Adaptation of the 7Ps framework^[16]^ for the TPP.

| **7Ps category** | **Description** | **Rationale** | **Role/representation** |
|---|---|---|---|
| Patients and the public | Representatives of organisations supporting deaf children, deaf adults and their families | Captures lived experience of the diagnostic pathway and family priorities, including communication and accessibility needs. | TPP Development Group |
| Providers | Paediatric audiology, newborn hearing screening, audiovestibular medicine, paediatric and otolaryngology services | Covers the screening, diagnostic and habilitation pathway for deaf children. | TPP Development Group |
| Purchasers | NHS trust audiology and procurement leads, clinical engineering and national procurement bodies | Responsible for equipment selection, procurement, maintenance and implementation. | TPP Development Group |
| Payers | NHS England and integrated care board commissioners | Responsible for commissioning, capital funding and adoption. | TPP Development Group |
| Policymakers | National programme, health technology assessment, guideline, regulatory, accreditation, professional and education bodies | Evaluates evidence and establishes guidance, standards, training requirements and policy. | TPP Development Group |
| Product makers | ABR and ASSR technology developers and manufacturers | Provides technical and commercial feasibility perspectives. | Excluded from the TPP Development Group; engaged through the consultation |
| Principal investigators | Clinical, scientific, engineering and methodological researchers, including auditory electrophysiology and signal processing | Provides diagnostic, technical and methodological expertise. | TPP Development Group |

Consensus meetings will be quorate when more than a third of members attend. Members who do not complete a Delphi survey within 14 days, after up to two reminders, will be considered to have withdrawn. Completion of the consensus process will normally be required for authorship of the final publication. Participation, response rates and withdrawals will be reported, and meetings and materials will be made accessible, including through captioning where required.

## 5. Methodology

The TPP will be developed in three phases, scoping, drafting and consensus-building, adapted from the WHO procedure^[14]^ and the framework of Cocco *et al*.^[12]^, and reported in line with ACCORD^[17]^ and DELPHISTAR^[18]^.

### 5.1 Phase 1: Scoping

The scope was developed and agreed with NHS England, covering the clinical problem, intended use, population, setting, pathway position and practical considerations, and is recorded in a Scope Statement. An initial TPP Development Group meeting will agree the domains and prioritised characteristics for drafting.

### 5.2 Phase 2: Drafting

Drawing on the Scope Statement, published evidence, professional guidance and specialist advice, the Steering Group will draft the TPP across clinical scope, technology scope, analytical and clinical performance, operational, human factors, infrastructure, economic, regulatory and environmental domains^[12]^, proposing minimum and desirable values for each characteristic with supporting evidence, assumptions and uncertainties documented.

Drafting will address the practical considerations identified by the Kingdon review and national guidance. Where evidence allows, outcome-based performance specifications will be considered^[19]^, and characteristics that may be generalisable to other diagnostic hearing technologies will be identified.

### 5.3 Phase 3: Consensus-building

Consensus will be developed through an up-to-three-round modified Delphi. Rounds 1 and 2 will rate and refine the draft; a final round after public consultation will address unresolved and materially revised characteristics. Members will independently rate each minimum and desirable criterion on a 4-point scale (fully disagree, mostly disagree, mostly agree, fully agree or no-opinion), and explain any disagreement^[15,17,18]^.

Consensus for inclusion is defined a priori as at least 75% of evaluative responses selecting mostly agree or fully agree, the median threshold identified in a systematic review of Delphi studies^[20]^. No-opinion and missing responses will be excluded from the denominator and reported separately. Individual responses will remain confidential, and consensus meetings will explore reasons for disagreement and agreed revisions, with consensus status determined by subsequent independent rating.

#### Consultation

The revised draft will be open for public consultation for up to 14 days, promoted by Group members, NHS England and relevant professional and patient organisations. Through an online survey, respondents will identify their stakeholder perspective and interests, with developer and industry responses summarised separately. Responses will be treated as advisory evidence, and the disposition of each material comment will be documented.

#### Final consensus and validation

Material revisions will be reviewed at a final consensus meeting and, where required, re-rated. The final TPP will be checked and approved by the development group members. Characteristics not reaching consensus will be revised, excluded or recorded as unresolved, with the disagreement and implications for further research documented.

## 6. Ethics and patient and public involvement

This consensus-development study does not recruit patients as research participants or involve patient data, samples or interventions, and Research Ethics Committee review is not required. Representatives of organisations supporting deaf children and their families will be Group members and contribute throughout. Public contributors will be reimbursed in line with NIHR guidance.

## 7. Outputs and dissemination

This protocol will be published on a protocol or pre-print server before the first Delphi round. The final TPP report will be prepared for publication by NHS England and will include the agreed TPP, methodology, percentage agreement and response counts, changes between rounds and a summary of the public consultation. The work aims to be completed by end of March 2027.

## Data Availability

All data produced in the present work are contained in the manuscript

## Declarations

### Funding

This work is commissioned and funded by NHS England (Office of the Chief Scientific Officer). The views expressed are those of the authors and not necessarily those of NHS England or the Department of Health and Social Care.

### Competing interests

LM and MPM are directors and shareholders of Insightful Health Ltd who has been commissioned by NHS England to deliver this work. No other authors have any other declarations of interest. Declarations of interest for all authors and TPP Development Group members will be published with the final TPP.

### Author contributions

LM and MPM prepared the first draft. All authors reviewed and approved the protocol.

